# Digital Histology using Multiphoton Microscopy for rapid intraoperative diagnostics in neuro-oncology

**DOI:** 10.64898/2026.12.08.26368515

**Authors:** Niclas Hinselmann, Lisa Siemers, Jan-Lucas Straeten, Jakob Matschke, Jessica Kren, Jan Philip Kolb, Matthias Strauch, Niloofar Khosravi, Álvaro Vega Pérez, Matteo M. Bonsanto, Julia E. Neumann

## Abstract

Intraoperative histopathological assessment guides neurosurgical decision-making but relies on frozen sections, which are labor-intensive, tissue-destructive and can delay surgery. We evaluated multiphoton microscopy (MPM) with rapid virtual hematoxylin and eosin (H&E) rendering as a digital alternative for intraoperative neuropathology. One hundred prospectively collected neurosurgical specimens were imaged after rapid staining with DAPI and eosin and independently assessed by two neuropathologists without prior training in MPM interpretation. MPM preserved key histomorphological features across major central nervous system tumor entities while retaining specimens for potential downstream analyses. In the 96 specimens with representative tumor tissue, sensitivity for tumor detection was 97.4%, at least one reader recognized tumor in every case, and the correct entity was named among the differential diagnoses in 83.9% of tumor-confirmed cases. Interobserver agreement was substantial (Gwet’s AC1 = 0.74). MPM thus provides familiar H&E-like images for rapid, tissue-preserving intraoperative diagnosis and a scalable foundation for digital neuropathology and telepathology.

## 1 Introduction

Modern medicine is increasingly shaped by an aging population and the associated rise in tumor incidence, resulting in a continual increase in the number of histological examinations performed each year (Ju et al., 2023; Walsh & Orsi, 2024). At the same time, technological advances in imaging and AI-assisted analysis are rapidly evolving (Bera et al., 2019). Nevertheless, formalin-fixed, paraffin-embedded (FFPE) tissue sections remain the gold standard for routine histological examination, with paraffin embedding itself having been introduced in the 19th century (van der Lem et al., 2021). For paraffin histology, tissue is first fixed in formalin for approximately 24 hours, then gradually dehydrated, embedded in paraffin, and sectioned into 1–5 µm using a microtome (Masuda et al., 2021). These sections are typically stained with hematoxylin and eosin (H&E) and subsequently examined by a pathologist using conventional light microscopy (Fischer et al., 2008). The turnaround time from sample arrival to diagnosis therefore generally exceeds 24 hours.

Frozen sections are used to support intraoperative and time-critical decision-making. In this procedure, tissue is rapidly cryofixed and immediately sectioned (Arcega et al., 2019). However, the method is prone to artifacts such as tissue tearing, which, together with the greater section thickness of approximately 5-8 µm (Zulkarnain et al., 2020), may compromise morphological quality and diagnostic accuracy, particularly in small specimens (Taqi et al., 2018).

In addition, frozen-section analysis involves multiple steps, including specimen transport to the pathology laboratory, tissue processing, cryosectioning, staining, and microscopic evaluation. Even under optimal conditions, this process typically takes approximately 20 minutes and may take up to an hour (Movahed-Ezazi et al., 2023), often requiring a temporary pause in surgery.

In parallel, several optical imaging techniques have emerged as rapid and potentially less labor-intensive alternatives to conventional frozen-section histology. These methods aim to generate diagnostically interpretable digital images from fresh tissue with minimal specimen preparation. Depending on the modality, imaging can be performed without exogenous labeling or may require the application of a fluorescent dye. The resulting images can be digitally processed to resemble H&E-stained sections and transmitted directly to a pathologist, enabling rapid feedback to the surgical team and potentially shortening intraoperative turnaround times.

The techniques can be grouped according to their underlying contrast mechanism: vibrational spectroscopic imaging; reflectance and fluorescence confocal microscopy, applied either in vivo (intraoperative or endoscopic) or ex vivo; and nonlinear optical microscopy based on multiphoton excitation. Although all aim to characterize tissue rapidly with minimal processing, they differ markedly in contrast mechanism, achievable resolution, field of view, and resemblance to conventional histology.

Stimulated Raman scattering microscopy (NIO Laser Imaging System, Invenio Imaging Inc., Santa Clara, CA, USA) enhances the otherwise weak Raman signals to generate label-free molecular contrast from fresh, unprocessed tissue. The resulting images are digitally recolored using a lookup table to resemble H&E-stained sections, an approach termed stimulated Raman histology (SRH). SRH has been validated for intraoperative brain-tumor diagnosis, including by pathologists untrained in the technique (Orringer et al., 2017; Hollon et al., 2020; Neidert et al., 2022). Its contrast is intrinsically molecular, with H&E-like coloring generated computationally rather than through histological stains. Acquisition is also comparatively slow relative to multiphoton imaging because the intrinsic vibrational signal is far weaker than the fluorescence emitted by an exogenous dye and therefore requires longer pixel dwell times, limiting the area that can be imaged within an intraoperatively acceptable time window. Moreover, because the stimulated Raman signal is detected as attenuation of the transmitted beam, imaging is performed in transmission and requires thin squash preparation, which constrains the thickness and size of the specimen that can be assessed.

Confocal microscopy, in contrast, directly visualizes tissue microarchitecture. Intraoperative confocal laser endomicroscopy (CLE; ZEISS CONVIVO®) enables real-time, in vivo cellular imaging during surgery after administration of a fluorescent dye. However, its limited field of view (475 x 267 µm), single-channel grayscale output, and dependence on reader experience complicate interpretation relative to conventional H&E histology. A large German prospective multicenter trial did not demonstrate non-inferiority to frozen-section analysis across a mixed cohort of intracranial entities (Wagner et al., 2024). In contrast, prospective studies from Milan and Phoenix reported promising performance, particularly in tumor cores, but variable and sometimes low specificity at infiltrative glioma margins (Restelli et al., 2025; Xu et al., 2024, 2025).

Ex vivo confocal laser scanning microscopy surveys freshly excised specimens within minutes. Current commercial implementations rely on a single fluorescent nuclear dye, typically acridine orange. An eosin-like cytoplasmic channel is derived from reflectance rather than from a second stain and present only in some implementations (VivaScope®), whereas other systems provide no second contrast at all and remain single-channel (SamanTree®). Additional fluorophores can be combined: the acidic dye Fast Green FCF, which binds proteins of the extracellular matrix such as collagen, has recently been added to acridine orange to improve the depiction of the extracellular matrix, thus strengthening the eosin-like component of the digital image (Nackenhorst et al., 2024). Standard implementations, however, use a single dye, producing digitally recolored rather than a truly dual-stained image (Grizzetti and Kuonen, 2022). High-throughput systems (SamanTree®) achieve rapid, large-area imaging through massively parallel acquisition, but at comparatively low resolution. An initial brain-tissue series found that, although tumor-cell presence could be recognized, exact histological diagnosis was considerably less reliable (Bolton et al., 2026). Ex vivo confocal microscopy (e.g. using VivaScope® systems) has been evaluated mainly in non-neural tissues such as skin, prostate and breast (Pérez-Anker et al., 2020; Rocco et al., 2021; Nackenhorst et al., 2022). In brain tissue, a dermatology-designed ex vivo confocal microscope with acridine orange staining was applied to a small series of 20 tumor specimens and allowed tumor tissue to be identified and most grading criteria to be assessed, although no diagnostic accuracy figures were reported (Forest et al., 2015).

Multiphoton microscopy (MPM) differs from these approaches in several respects. Nonlinear excitation is confined to the focal volume, providing intrinsic optical sectioning with little out-of-focus background. Epi-detection of the emitted fluorescence eliminates the need for transmission imaging or a squash preparation, allowing intact specimens to be imaged over large areas while preserving the tissue for subsequent paraffin histology and molecular analysis.

Previous studies have reported relatively high sensitivity and specificity for MPM in the histopathological assessment of breast, prostate, and skin tissue (Tao et al., 2014; Cahill et al., 2020; Ching-Roa et al., 2022). Earlier applications frequently used surrogate fluorescent dyes such as acridine orange to enhance contrast. More recent studies, however, have shown that conventional histological dyes, including hematoxylin and eosin, can also be directly excited using MPM (Sun et al., 2019). This approach generates virtual H&E images that closely resemble conventional histological sections, enabling interpretation without the need for retraining of pathologists. Building on these strengths, the present study focuses on MPM with intrinsic optical sectioning and stain-based, H&E-like imaging while preserving the specimen for subsequent analysis (Cahill et al., 2018).

In this prospective study, we investigated the ability of MPM to address common intraoperative diagnostic questions in neuropathology in 100 tissue specimens. Specifically, we evaluated whether MPM provides rapid, high-resolution visualization of tissue architecture and cellular morphology comparable to conventional histology, thereby supporting intraoperative diagnostic decision-making. To assess diagnostic reliability, two board-certified neuropathologists independently evaluated the MPM images and compared their findings with conventional gold-standard FFPE-based histology.

## 2 Results

### 2.1 Patient Cohort

A total of 246 patients were screened, of whom 88 were excluded due to lack of consent and 58 for other reasons (lack of staff, cancellation of surgery, technical reasons), resulting in a final cohort of 100 patients (Figure 1A, Supplementary Table 1). The cohort comprised 47 male and 53 female patients, with a mean age of 62.5 (SD+/-14.0) years (range, 26–89 years, Figure 1B).

**Fig. 1:**
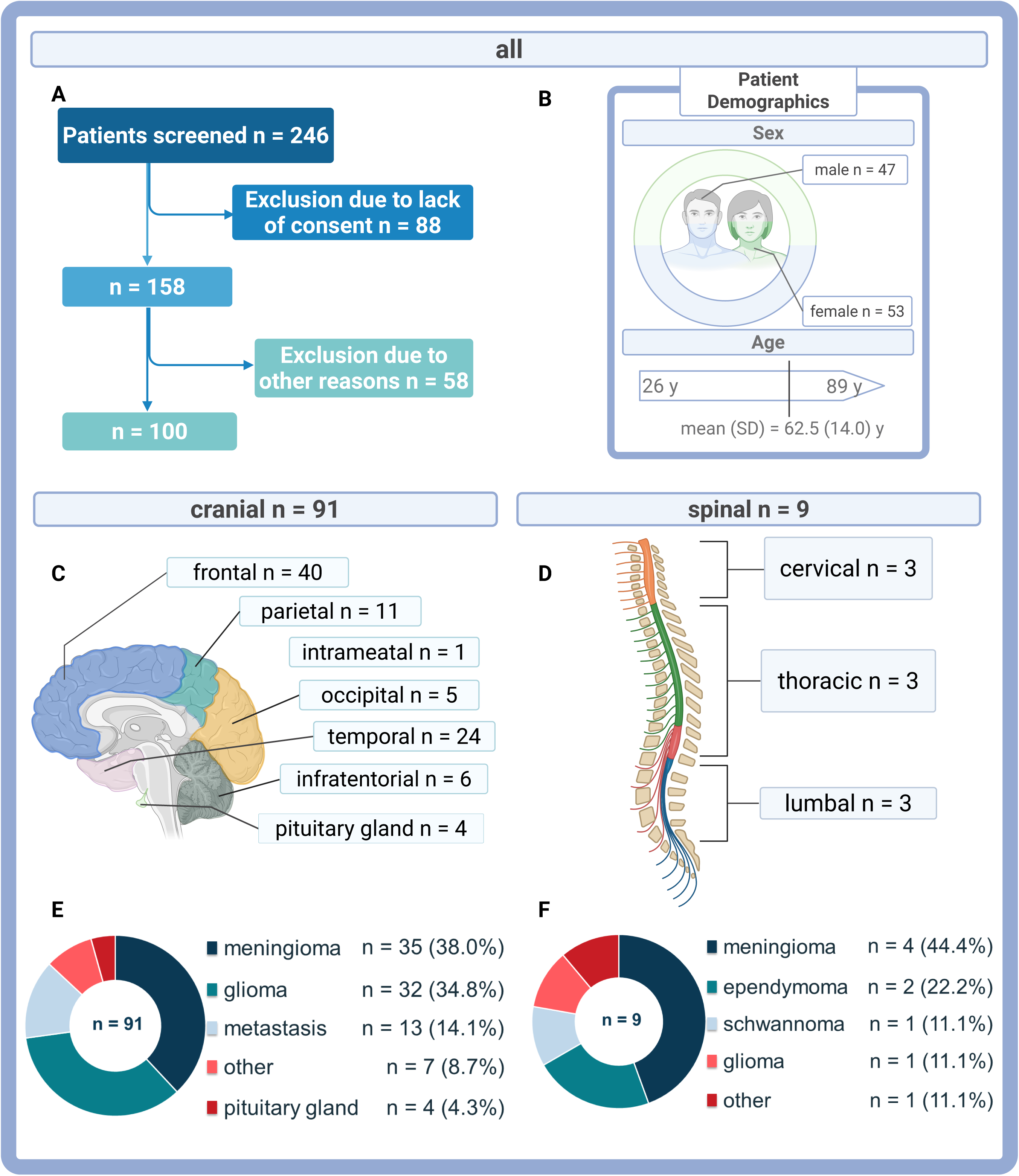
Cohort characteristics, lesion distribution and tumor categories. (A) Of 246 patients screened, 100 were included (88 excluded for lack of consent, 58 for other reasons). (B) Cohort: 47 male, 53 female; mean age 62.5 years (SD +/- 14.0, range 26–89). Lesion distribution is depicted in intracranial (C) and spinal (D) compartments. Tumor category distribution in intracranial (E) and spinal (F) compartments. Created with Biorender.com (Bonsanto, M., 2027, https://BioRender.com/kvfs9v6)

Intracranial lesions were most frequently located in the frontal (n = 40) and temporal lobes (n = 24), followed by the parietal lobe (n = 11), infratentorial region (n = 6), the occipital lobe (n = 5), pituitary gland (n = 4) and intrameatal region (n = 1, Figure 1C). Histopathological analysis of intracranial tumors revealed meningioma (38%, n = 35) and glioma (34%, n = 32) as the predominant diagnostic groups, with metastases (14%, n = 13), pituitary tumors (4%, n = 4), other tumor types (9%, n = 7) observed less frequently (Figure 1 E).

Spinal lesions were less common and distributed across lumbar (n = 3), thoracic (n = 3) and cervical (n = 3) segments (Figure 1D). Among spinal tumors, meningioma was the most frequent diagnostic group (44%, n = 4), followed by ependymoma (22%, n = 2), while schwannoma, glioma and other tumor types each accounted for 11% (each n = 1; Figure 1F).

### 2.2 MPM can visualize characteristic histomorphological features of brain tumors

For intraoperative assessment all 100 tissue samples were processed using the MPM workflow (Figure 2). In addition, post-MPM tissue, as well as a separate tissue part was fixed in 4% formalin and sent to the Neuropathology department for routine processing. Using the MPM technology, specimens with a tissue area of up to 28 × 18 mm can be imaged with a selectable imaging plane at up to 30–40 µm below the tissue surface. Figures 3 to 5 show a detailed comparison of digital MPM images to gold standard H&E-stained tissue sections from paired FFPE samples. In the image acquisition process, individual image tiles are acquired sequentially and stitched into a complete image, which can result in stitching artefacts (see cases 6K, 6V and 5N; Figs. 3, 4).

**Figure 2:**
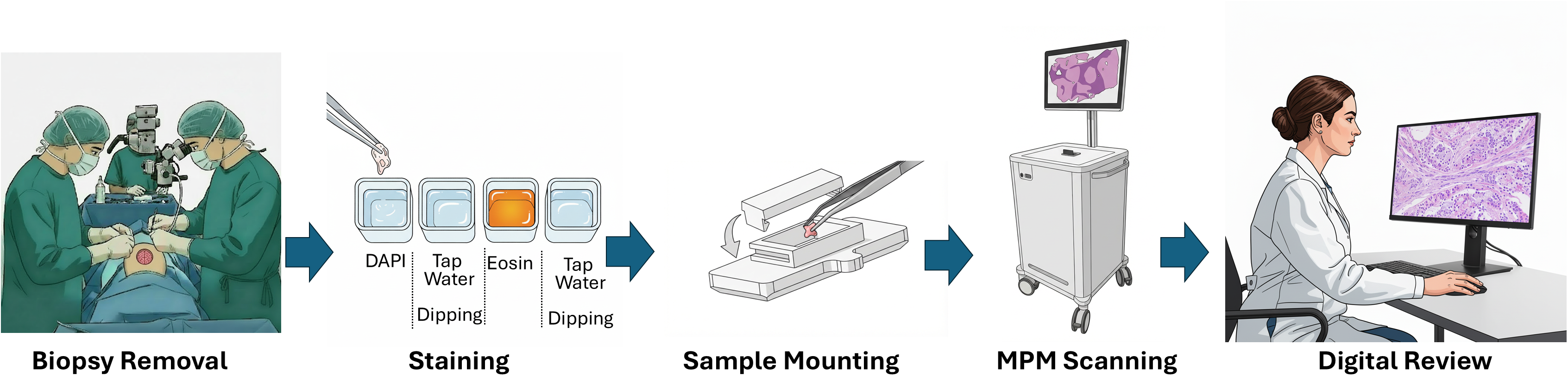
End-to-end workflow of ex vivo biopsy assessment using MPM. After surgical biopsy removal, specimens are rapidly stained (DAPI and eosin), mounted in a sample holder, and imaged with a MPM scanner. The resulting digital images are then reviewed on a workstation, enabling near–real-time histopathologic evaluation.

**Figure 3:**
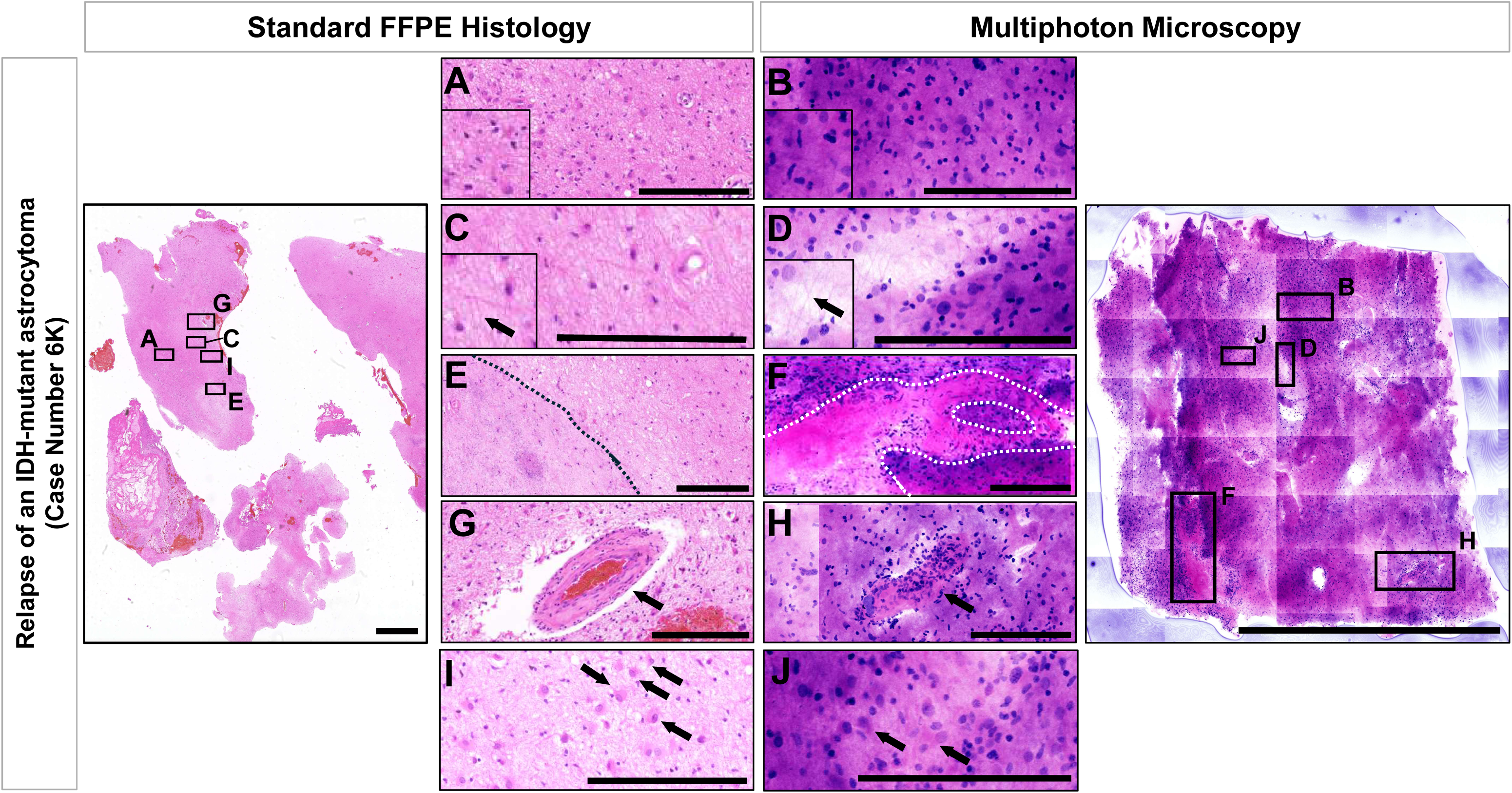
Comparison of digital MPM with standard FFPE histology in glioma. Material of a relapse of an IDH-mutant astrocytoma (case number 6K), initially CNS WHO grade 2. Inserts show nuclear atypia (A, B), neoplastic fibrillary astrocytic cells (C, D; labeled with arrows), necrotic sites (E, F; transition between necrotic and healthy tissue marked by dashed line), thrombotic and inflamed vessels (G, H, labeled with arrows), and gemistocytes (I, J; labeled with arrows) found in FFPE histology and MPM images. Scale bars of overview pictures: 2000 µm; scale bar of detail pictures: 200 µm.

**Figure 4:**
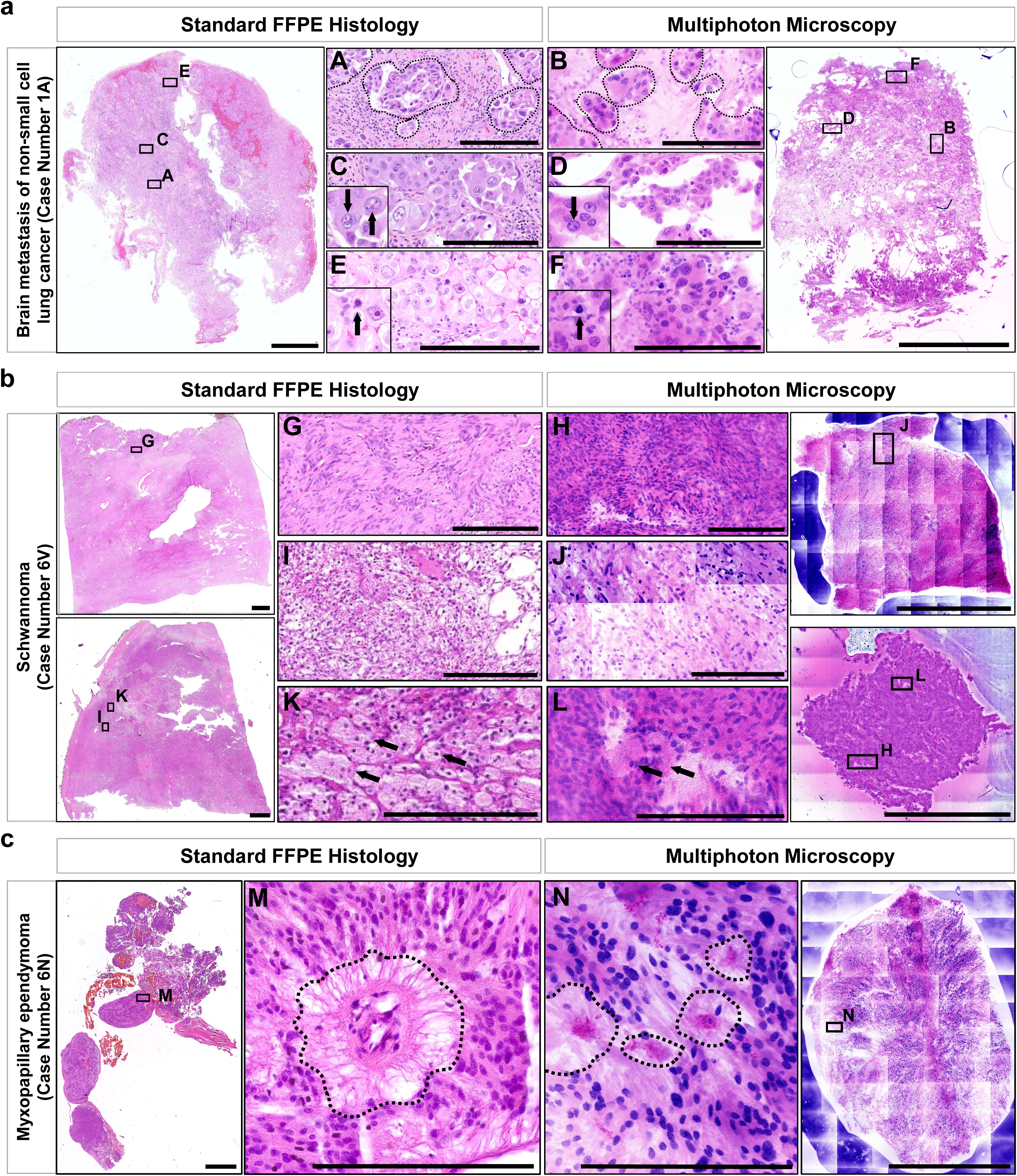
Comparison of multiphoton microscopy and standard FFPE histology in various tumor entities. **(a)** Case 1A: brain metastasis of non-small cell lung cancer. Insets show embedded tumor cell clusters surrounded by stromal tissue (A, B; outlined with dashed lines), multiple nucleoli in nuclei of tumor cells (C, D; labeled with arrows), and mitotic cells (E, F; labeled with arrows). **(b)** Case 6V: Schwannoma. Insets show dense Antoni A (G, H), loose Antoni B (I, J) and infiltration by macrophages (K, L; labeled with arrows). **(c)** Case 6N: myxopapillary ependymoma. Characteristic pseudo-rosettes are marked with dashed lines. Scale bars of overview pictures: 2000 µm; scale bar of detail pictures: 200 µm.

**Figure 5:**
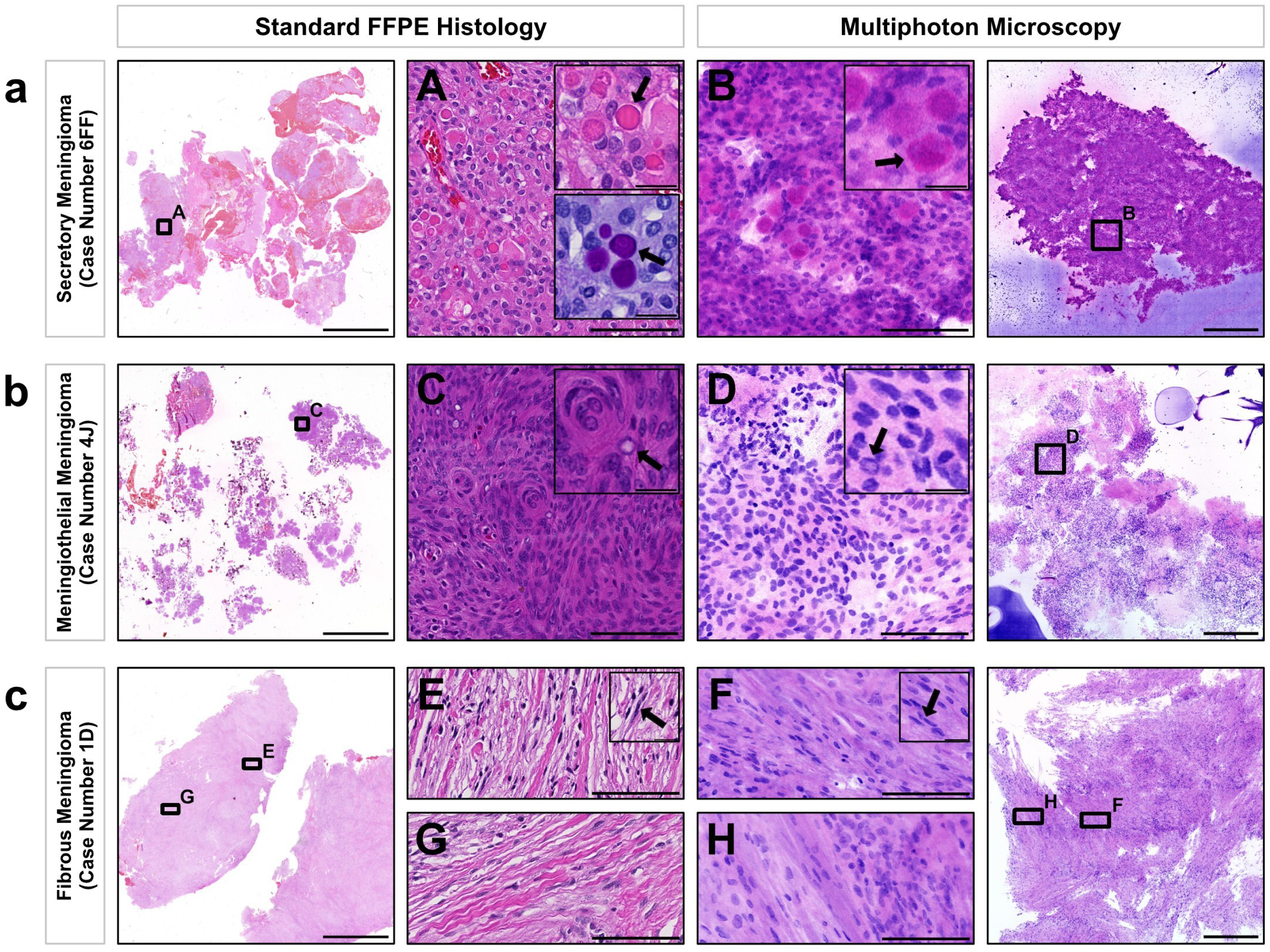
Histological characteristics of meningioma subtypes are depicted in digital MPM images. **(a)** A case of a secretory meningioma (case number 6FF). Insets show eosinophilic round secretions (A, B; labeled with arrows). The bottom insert of A depicts PAS-positivity of secretions in the respective PAS-staining. **(b)** A case of a meningothelial meningioma (case number 4J). Insets show nuclear pseudo-inclusions (C, D; labeled with arrows). **(c)** A case of a fibrous meningioma (case number 1D). Insets show spindle-shaped cells in fascicles (E, F; labeled with arrows) and ropey collagen (G, H). Scale bars of overview pictures: 5000 µm, scale bar of insets: 100 µm, scale bar of detail pictures: 20 µm.

Accurate calling of tumor versus surrounding brain tissue in an intraoperative context is important for neurosurgical decision making. Entity discrimination can further influence the operative procedure, e.g. for some entities a supramarginal resection is beneficial (e.g. glioblastoma) whereas operation would be stopped in case of lymphoma. To illustrate the range of histological features provided by the technique presented, diverse primary brain tumors, metastases and meningiomas are displayed (Figures 3, 4, 5). In a case of a relapse of an initial CNS WHO grade 2 IDH-mutated astrocytoma (case 6K, Figure 3A-D) the MPM images were sufficient to identify nuclear atypia and neoplastic fibrillary astrocytic cells, both key features of glioma which were confirmed in FFPE histology (Fig. 3, A-D). MPM images provided clear distinction of areas of necrosis from surrounding healthy tissue, indicating tumor progression (Fig. 3, E-F). Additionally, prominent blood vessels (Fig. 3, G-H) and gemistocytic tumor cells (Fig. 3, I-J) could be detected both in FFPE histology and MPM images. Hence MPM imaging revealed typical features of gliomas together with grading-relevant information (necrosis, blood vessel architecture). For case 1A - metastasis of bronchial carcinoma - the MPM images revealed striking features of carcinoma metastases. Tumor cell clusters were visibly distinct from surrounding stromal tissue (Fig. 4a, A-B). Within these clusters, the MPM images provided the necessary resolution to reveal multiple nucleoli in the tumor cell nuclei (Fig. 4a, C-D) and to discover mitotic figures as a hallmark for a malignant tumor (Fig. 4a, E-F). In schwannoma, characteristic Antoni A (Case 6V, Fig. 4b, G-H) and Antoni B growth patterns (Fig. 4b, I-J) could be distinguished within the MPM images. Also, tumor infiltrating macrophages were found (Fig. 4b, K-L). For a spinal growing ependymoma (case 6N), MPM images displayed pseudo-rosettes and a loose microcystic tissue architecture, as characteristics for the myxopapillary subtype of ependymoma (Fig. 4c, M-N).

In addition to entity discrimination, morphological subtypes can be detected in single entities appreciated by the WHO classification of brain tumors (Louis et al., 2021). To investigate whether MPM imaging creates a basis for such further distinction of subtypes, a closer look on Meningioma subtypes within the study cohort was taken in a direct comparison of subtype-specific histological characteristics between standard FFPE histology and MPM imaging. The secretory meningioma is characterized by PAS-positive secretions of the tumor tissue, which can also be detected as weakly eosinophilic round structures in H&E stained FFPE tissue sections (Case 6FF, Fig. 5a, A). MPM images showed eosinophilic round secretions of various size similar to gold-standard H&E FFPE histology (Fig. 5a, A-B). Another comparison of MPM and FFPE histology portrays the subtype distinction of meningothelial meningioma based on nuclear pseudo-inclusions, brightly appearing cytoplasmic invaginations and indistinct cell borders (a phenomenon called pseudosyncytial growth pattern (Case 4J, Fig. 5b, C-D)). Lastly, MPM histology also offered the opportunity of detailed observation of subtype-specific characteristics in a case of fibrous meningioma (Case 1D). Here, spindle-shaped cells in fascicles and ropey collagen as typical features of the fibrous subtype of meningioma are displayed by both techniques compared, MPM and FFPE H&E histology (Fig. 5c, E-H).

### 2.3 Technical modifications and challenges in intraoperative diagnostics using the MPM system

Over the course of the study, we observed recurring challenges and artefacts in MPM images (Figure 6). Some samples displayed large dark patches within the tissue. These occurred due to air bubbles between the sample tissue and the sample holder during sample preparation and mounting (Fig. 6a, A). During the transfer of the sample into the sample holder, lint might attach to the sample which then appears as thick transparent lines on the images (Fig. 6a, B). Additionally, the staining liquid might leave some residues on the tissue, resulting in small dark blue specks, which could be misinterpreted as necrotic cells (Fig. 6a, C). In these cases, it is important to take basic clinical information into account to assess whether necrosis is to be expected or not.

**Figure 6:**
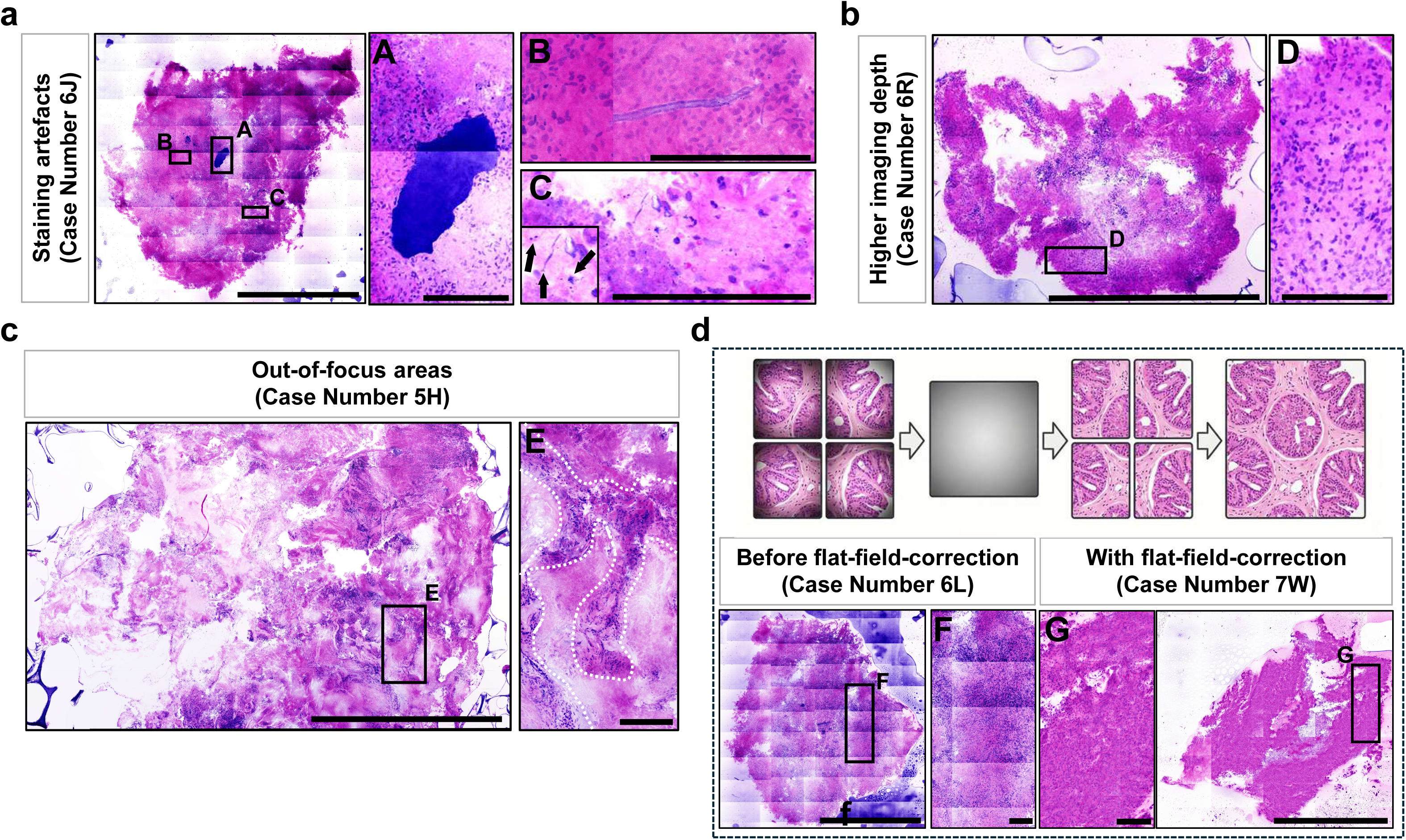
Depiction of current pitfalls of MPM images and technical modifications. **(a)** The staining and sample mounting can lead to air bubbles in the liquid surrounding the tissue looking like dark patches (A). Lint may appear as thick transparent lines (B) and small specks may appear as staining artefacts (C). **(b)** The greater optical section thickness of MPM compared with 2 µm FFPE sections and less defined cell borders can lead to a false syncytium effect in samples (D). **(c)** The sample mounting resulted in out-of-focus areas due to uneven tissue or insufficient staining, leading to areas falsely resembling necrosis (E). **(d)** Uneven distribution of light signals during image acquisition resulted in dark edges of tiles. Mathematical flat-field-correction which is now implemented in the workflow tackled this problem resulting in smoother stitching of edges. Panels show a comparison of edges before (F) and after (G) flat field correction. Scale bars of overview pictures = 2000 µm; scale bar of detail pictures = 200 µm.

While standard H&E histology of FFPE tissue uses sections of 2 µm thickness, the optical section of MPM is several micrometers thick and thus closer to the frozen sections currently used for intraoperative diagnostics. This resulted in a seemingly higher density of cells in MPM images compared to the same sample looked upon in H&E stained FFPE tissue – a bias that must be considered when interpreting tumor cell density (Fig. 6b). Limitations in optical resolution hampered identification of cell borders in some cases. This false syncytium effect resulted in difficulties for the assessing neuropathologists to determine the tumor identity (Fig. 6b). It is important to note that this did not have an influence on the overall success rate of the pathologists in telling the tumor tissue apart from healthy tissue in these cases. Nevertheless, this should be considered when using MPM images for tissue differentiation. A brief introduction to such MPM-specific image features before clinical implementation is therefore advisable and may further improve entity-level interpretation.

Over the course of the study, it further became apparent that some MPM images exhibited inhomogeneous sharpness. This was caused by uneven tissue surfaces that were not uniformly flattened within the sample holder. As a result, some regions of a specimen were in focus, whereas other regions of the same sample were out of focus which may be mistaken for necrosis (Fig. 6c, E). Improvements are the subject of future work.

The process of image generation involved the acquisition of multiple image tiles, which were automatically stitched to generate one overview picture of the whole sample. The corners of these tiles often appeared darker in comparison to the middle part due to an uneven distribution of light and signal (Fig. 6d). This effect was only partly counteracted by the stitching process used during this study, leading to color distortions at tile edges, contributing to an inhomogeneous appearance of the tissue (see also Figs. 3, 4, 5). From the seventh batch of the study onward, a mathematical flat-field correction was applied together with an improved stitching procedure to compensate for illumination inhomogeneities. This approach produced a more uniform illumination profile, resulting in improved image homogeneity, reduced stitching artefacts and smoother transitions between adjacent image tiles (Fig. 6d, F–G). This improved technique can also be observed in case 7W (Fig. 6).

### 2.4 High diagnostic success rates using MPM

All included cases were assessed independently by two experienced neuropathologists (NP1 and NP2) without prior training in the interpretation of MPM images. Neither reader received formal training. Despite the mentioned pitfalls, the close resemblance to the established H&E histology enabled the raters to interpret the 100 cases confidently without dedicated training. FFPE H&E histology work-up of post-MPM imaged cases revealed that four tissue samples used for MPM image acquisition did not include representative tumor material. This led to the exclusion of these cases in the subsequent assessment of diagnostic accuracy. In these four specimens, neither neuropathologist reported tumor tissue on the MPM images, in line with the reference histology; however, four cases are too few for a meaningful estimate of specificity.

For evaluation of the success rates of the remaining 96 cases, the findings of the two participating neuropathologists were categorized (Fig. 7a). On decision level 1, the findings were categorized either as “tumor confirmed” or “tumor not confirmed”. This classification was based on whether the assessing neuropathologist correctly identified tumor presence in the tissue at hand. On decision level 2, it was further assessed whether the entity was correctly identified by the neuropathologist. Prerequisite was that the respective neuropathologist had confirmed the tumor presence on decision level 1. Here, three categories were considered: “correct tumor entity suspected” was given when the neuropathologist named the correct entity as the diagnosis or among the differential diagnoses. In cases rated as “no further tumor classification” the neuropathologist did recognize the tumor but did not give any further information on a suspected tumor entity. Cases were classified as “false tumor entity suspected” when the neuropathologist suggested entities not concordant with the final clinical diagnosis.

**Figure 7:**
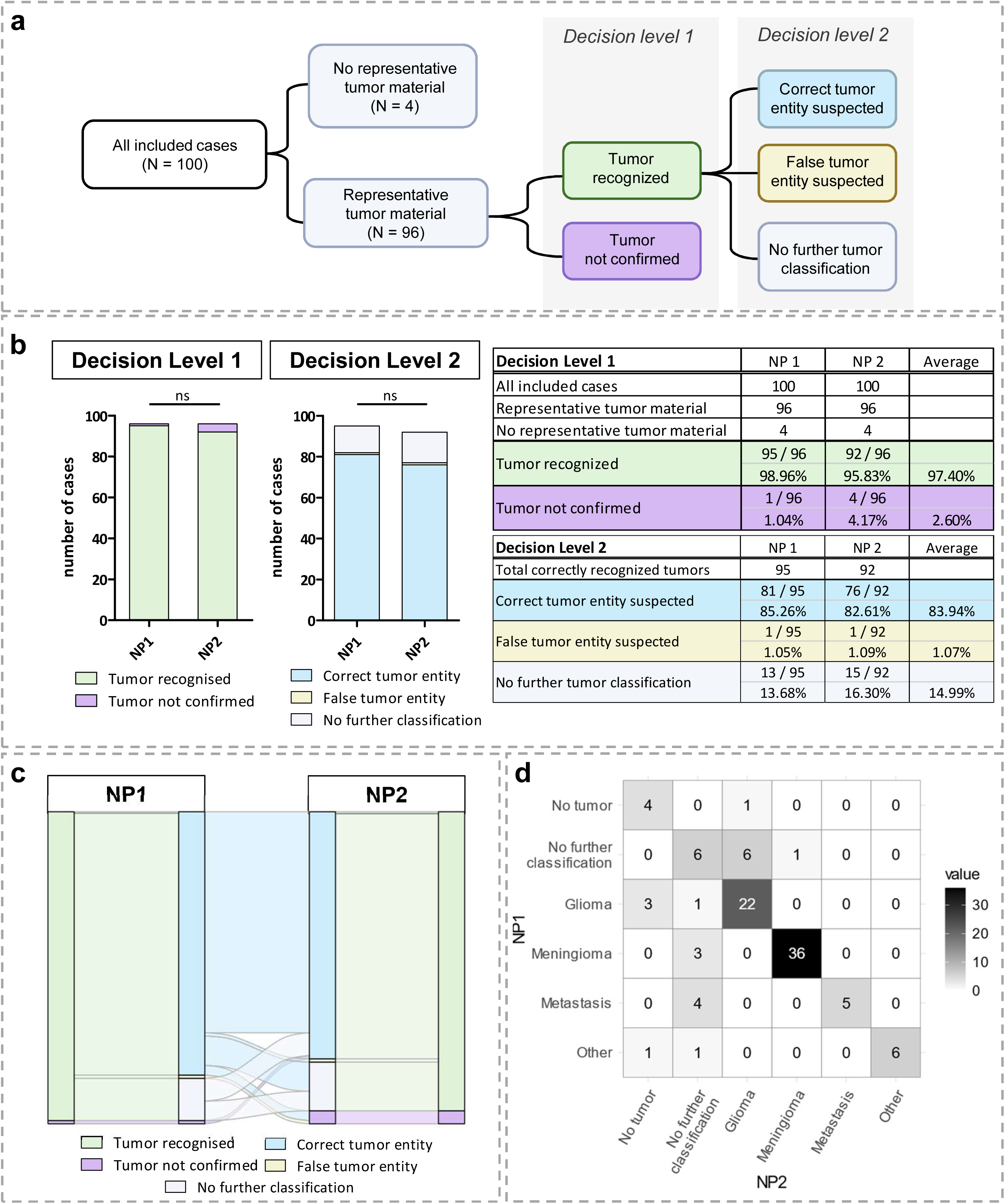
Statistical evaluation of diagnostic success rates. **(a)** Scheme of the decision tree used to evaluate diagnostic accuracy. Of a total of 100 cases, for four cases the material used for MPM images did not contain representative tumor material. The diagnostic success rates for the remaining 96 cases were assessed by classifying the findings of both neuropathologists (NPs) according to this scheme after comparing them to the final diagnosis. **(b)** Overview of classification of cases on decision level 1 (Fisher’s exact test: p = 0.368 (tumor recognized/tumor not confirmed)) and decision level 2 (Fisher’s exact test: p = 0.692 (correct entity suspected/correct entity not suspected)). **(c)** Sankey diagram depicting the overlap of categorized cases between the two NPs. **(d)** Consensus matrix showing the distribution of agreement between both NPs (Cohen’s Kappa: k = 0.719).

In the context of intraoperative assessment, it is most important whether the investigated area harbors a tumor or not. Thus, for calculating the overall success rate, decision level 1 was considered. From the 96 cases, NP1 recognized the tumor in 95 of the cases (98.96%), while NP2 correctly identified the tumor in 92 of the cases (95.83%, Fig. 7b). This corresponds to a pooled sensitivity for tumor detection of 97.40% (187/192 reads; 95% CI 94.0–98.9%). The pooled false-negative rate was 2.60%: NP1 did not confirm the tumor of one case (1.04%), NP2 in four cases (4.17%). A Fisher’s exact test was conducted to compare the classification of cases between the neuropathologists. No significant difference in the classification was found (*p* = 0.368).

Decision level 2 offers insight into the attempt of more detailed histopathological diagnostics with MPM technology beyond the important question of tumor occurrence in the sample. Having correctly identified the presence of a tumor in the given tissue, the assessing neuropathologists were able to mention the correct tumor entity within their differential diagnoses in 83.94% of the tumor-recognized cases (NP1: 85.26%, NP2: 82.61%). No further differentiation of the tumor entity was made in 14.99% of the tumor-recognized cases (NP1: 13.68%, NP2: 16.30%). Only in 1.07% of the tumor-recognized cases (NP1: 1.05%, NP2: 1.09%) an incorrect differential diagnosis was proposed by the assessing neuropathologists. Again, a Fisher’s exact test comparing the classification of “correct entity suspected” and “correct entity not suspected” between the two neuropathologists showed no significant difference (*p* = 0.692). Overall, this shows that MPM imaging provides the platform to develop first hypotheses on the tumor entity additionally to the detection of tumor material in the sample. To further assess the interrater variability, the overlap of the classification for the cases has been visualized using a Sankey diagram (Fig. 7c). It shows that for the majority of cases there was a consensus between the two neuropathologists. Only for a small subset of cases there was a discrepancy. Raw agreement across the four categories was 77.1% (74/96) and agreement on tumor presence 94.8% (91/96). Cohen’s kappa indicated only fair agreement (κ = 0.262); this reflects the well-known kappa paradox, as kappa is strongly depressed when most cases fall into a single category (Feinstein & Cicchetti, 1990; Byrt et al., 1993). Prevalence-robust measures indicated substantial agreement (Gwet’s AC1 = 0.74; prevalence- and bias-adjusted kappa, PABAK = 0.69; Gwet, 2008), with a high consensus for cases in which both neuropathologists suspected the correct tumor entity. Focusing on the main diagnostic categories (no tumor, no further classification, glioma, meningioma, metastasis, other) the agreement of both neuropathologists was substantial (κ = 0.719, see Figure 7d). Most importantly, there was no case in which neither neuropathologist confirmed the tumor; with double reading, tumor was thus recognized in all 96 representative specimens. In four of the five cases the other neuropathologist was even able to suspect the correct tumor entity, suggesting that individual discrepancies reflect differences in reader experience with MPM images rather than missing diagnostic information in the images themselves (Fig. 7c). This mirrors everyday clinical practice, in which a colleague is commonly consulted in case of doubt. The fact that there are no instances where the tumor could not be confirmed at all demonstrates that MPM images provide a reliable platform for tumor detection in a clinical setting.

Taken together, our results demonstrate that MPM can provide virtual histology images closely resembling gold-standard H&E-stained tissue sections, resulting in a high sensitivity for intraoperative tumor detection. As the image acquisition process is a fast and easy workflow that creates digital images which are directly transferable to the assessing neuropathologist, the method is time-efficient and may enable intraoperative diagnostics in a telepathology setting. Finally, MPM is a non-destructive imaging technique: post-MPM tissue was successfully processed for routine FFPE H&E histology, whereas its suitability for molecular analyses remains to be demonstrated.

## 3 Discussion

In this prospective study, we evaluated stained, virtual-H&E MPM for neuropathologist-based intraoperative diagnosis of neurosurgical specimens. Its central message is that the virtual H&E images generated by MPM carry enough diagnostic information for experienced neuropathologists to recognize tumor tissue reliably without dedicated technique-specific training. MPM thus behaves less like a new imaging modality that pathologists must learn to read, and more like a faster, sectioning-free route to the histological image they already interpret every day.

Slide-free virtual-H&E imaging is not in itself new: pseudo-H&E reconstructions have been demonstrated repeatedly, though largely in non-neural tissues and ex vivo settings (Cahill et al., 2020; Ching-Roa et al., 2022; Sun et al., 2019), and label-free multiphoton imaging has been applied to brain tumors for automated tumor-versus-brain discrimination (Uckermann et al., 2020). Closest to the present approach, Borah et al. (2023) recently produced true-H&E multiphoton images (third-harmonic generation and two-photon fluorescence from hematoxylin and eosin) of fresh human brain specimens that matched paraffin diagnoses for tumor-versus-normal classification without additional reader training, albeit in a small series (50 specimens from 8 patients, glioblastoma and normal brain only) and without entity-level assessment.

The present study applies the established virtual-H&E principle — here using DAPI as a nuclear stain together with eosin — but differs from this prior work on the axis most relevant to clinical adoption. Where earlier work either classified label-free contrast algorithmically for tumor delineation or demonstrated stained true-H&E imaging of brain only in a small, binary tumor-versus-normal feasibility series, we evaluate the stained virtual-H&E image as a clinical diagnostic tool: in a prospectively collected cohort, two independent neuropathologists read the images directly, without dedicated training, to address the actual intraoperative question of tumor presence and entity on sectioning-free fresh specimens. In this respect MPM complements optical-biopsy modalities such as Raman spectroscopy and confocal endomicroscopy, which have so far been more extensively validated in the central nervous system.

Placed alongside other intraoperative approaches, our results lie in a similar range, though the published figures are not directly comparable because studies differ in endpoint, reader and reference standard. Automated stimulated Raman histology matches conventional histology in multiclass accuracy, but in its pivotal trial the SRH images were read by a neural network (94.6%, without human input) and benchmarked against pathologists reading conventional H&E slides (93.9%), and the automated pathway classifies only a predefined set of tumor classes. Neuropathologists reading SRH images directly predicted the final diagnosis in 85.9% of 47 cases (77.6% for the glioma subset), compared with 93.1% for conventional whole-slide images (Movahed-Ezazi et al., 2023). Although SRH thus likewise yields a human-readable, H&E-like image, it differs from the present approach in practically relevant respects. First, its H&E-like appearance is assigned computationally to label-free lipid and protein contrast, so that nuclear and cytoplasmic features are inferred rather than directly stained (Orringer et al., 2017; Hollon et al., 2020; Meißner et al., 2024); this may contribute to the lower accuracy of direct SRH reading in gliomas noted above. Second, because the weak Raman signal is detected in transmission, the specimen has to be compressed into a thin layer, whereas MPM detects fluorescence in reflection and requires considerably less compression. Third, as the fluorescence of the applied stains is much stronger than the intrinsic Raman signal, MPM covers a considerably larger area per unit time: within an intraoperatively acceptable time window, whole specimens can be imaged, whereas SRH is typically applied to small tissue fragments of approximately 3 mm (Movahed-Ezazi et al., 2023). Conversely, SRH requires no staining step and has been validated in larger, multicentre cohorts, which the present single-centre study cannot yet match. For the confocal modalities, the picture is mixed. In a multicentre trial with 203 analysed patients with intracranial lesions, confocal laser endomicroscopy reached 87% diagnostic accuracy when read by a trained central neuropathologist (84–85% for two further blinded readers), compared with 91% for frozen sections, but its specificity for distinguishing tumor from non-tumor tissue was only 43.8% (Wagner et al., 2024). By comparison, no false-positive tumor call occurred for the four MPM specimens without representative tumor tissue (8/8 reads); this number is, however, far too small for a reliable estimate of specificity. The ex vivo Histolog® scanner yielded the exact diagnosis in 68% of 50 cases read by a single neuropathologist (Bolton et al., 2026). Both rely on single-channel contrast rather than an H&E-like two-color image. At infiltrative glioma margins, the specificity of in vivo CLE has also been limited: one prospective series reported 79% sensitivity but only 37% specificity (Xu et al., 2024), another 86.5–89.6% sensitivity with 72.7–79.4% specificity (Restelli et al., 2025). Margin assessment was not addressed in the present study and remains to be investigated for MPM as well. Against this background, MPM performed in the range of the established optical methods and clearly above the ex vivo confocal scanner, with the caveat that our entity-level endpoint (correct entity among the differential diagnoses) is more lenient than an exact-diagnosis endpoint. Conversely, our reading scheme allowed the neuropathologists to refrain from committing to an entity; such cases (14.99% of tumor-confirmed cases) correspond to a deferral rather than a misdiagnosis, and a definitely incorrect entity was suggested in only 1.07%. However, the CLE figures refer to all cases including non-tumor lesions, whereas our entity-level values refer to tumor-confirmed cases only. A setting closer to ours was examined by Iff et al. (2026): five blinded neuropathologists without prior CLE training assessed CONVIVO images of specimens from 100 brain tumor patients, acquired ex vivo, and distinguished neoplastic from non-neoplastic tissue in 70.7% and identified the tumor type in 47.5% of neoplastic data sets, with generally low diagnostic confidence and no observable learning curve. With comparable reader experience, MPM enabled markedly higher tumor detection (95.8–99.0%) and entity identification (82.6–85.3% of tumor-confirmed cases), consistent with the familiar H&E-like image contrast. MPM’s distinctive contribution is therefore not a higher headline accuracy but the coupling of reliable tumor detection with entity-level interpretation, performed by two neuropathologists reading the images directly on a familiar two-color virtual H&E without technique-specific training, while imaging large specimen areas without squash preparation and leaving the specimen intact for definitive histology. The future implication of AI-assisted diagnostics using MPM images harbors the potential to further increase diagnostic accuracy. As MPM images show high similarity to standard H&E-stained sections from FFPE tissue, data from the latter may even be used for training of such AI-assisted classification tools.

In our study, the pooled sensitivity for tumor detection was 97.40%. This lies in the range of the diagnostic concordance reported for conventional frozen-section analysis of CNS lesions (approximately 91–97%; Plesec & Prayson, 2007; Wagner et al., 2024), although the endpoints are not directly comparable, since frozen-section studies typically assess the exact diagnosis. Two features of the method plausibly explain the high diagnostic concordance observed. First, because excitation is confined to the focal volume, MPM produces optically sectioned images with little out-of-focus background, so that nuclear and architectural detail is preserved at a quality comparable to a thin physical section — the very features on which histological diagnosis depends. Second, rendering the DAPI and eosin channels into an H&E-like image aligns the output with the visual vocabulary of conventional pathology; this is the most likely reason interpretation succeeded without dedicated training and why interrater agreement was substantial. Modalities that instead present unfamiliar contrast, such as the grayscale images of confocal laser endomicroscopy, impose an additional interpretive burden that may limit both confidence and consistency.

The clinical relevance of these properties extends beyond speed. Because MPM does not consume the specimen, the same tissue remains available for subsequent FFPE histology, as shown by the routine H&E work-up of the imaged specimens in this study, and potentially for molecular work-up, which remains to be demonstrated — a decisive consideration in neuro-oncology, where the integrated diagnosis now depends on molecular data and where small biopsies are often the limiting resource. A sectioning-free, in-theatre workflow that yields a diagnostic image while leaving the specimen intact could therefore reduce both the turnaround burden and the personnel demands of frozen-section service at a time of documented pathology workforce shortage (Walsh & Orsi, 2024). The possibility to re-image the same specimen in a different plane would offer a practical advantage that physical sectioning cannot match, as informative features missed in one view could be recovered without re-cutting.

Several limitations qualify these conclusions. Assessment was confined to two readers at a single neuropathology center against an FFPE reference standard, which constrains generalizability to other institutions, scanners and observers. The entity- and subtype-level observations, although encouraging, were descriptive and should be regarded as hypothesis-generating. Finally, several imaging artefacts — air bubbles, the false syncytium effect arising from the greater optical section thickness, and residual tile-edge inhomogeneity — remain to be addressed by future refinements, and the real-world intraoperative turnaround time was not yet measured prospectively under operating-room conditions and remains to be confirmed. Furthermore, apart from four specimens without representative tumor tissue, the cohort contained no tumor-free control specimens, so that specificity could not be reliably estimated; the reference diagnosis was in general based on a separate tissue sample from the same lesion rather than on the imaged specimen itself; and all images were acquired with a pre-series device.

In summary, this prospective study demonstrates that MPM with virtual H&E rendering enables sensitive intraoperative identification of tumor tissue without dedicated training in neurosurgical specimens, with a tumor detection rate in the range reported for conventional frozen-section analysis and substantial interrater agreement. Because imaging requires no physical sectioning and is non-destructive, the technique simultaneously preserves tissue for subsequent FFPE histology and potentially molecular diagnostics, can be performed directly within the operating theatre, and produces images that can be shared digitally for telepathology.

Several developments will be required to translate these findings into routine clinical practice. Prospective validation in the real-time intraoperative setting, with systematic measurement of the time from resection to diagnosis and benchmarking against rapid frozen-section diagnosis, should confirm the workflow advantages suggested here. Multi-centre studies involving additional readers and scanner platforms will be needed to establish generalizability, and the integration of AI-assisted image analysis could automate tumor detection and entity classification while further compensating for residual imaging artefacts. Correlation of MPM findings with integrated molecular diagnoses, together with continued refinement of staining and mounting protocols, may ultimately establish MPM as a rapid, non-destructive complement — or alternative — to frozen-section analysis in neurosurgical practice.

## 4 Material & Methods

### 4.1 Study Design

A total of 100 specimens were collected at the Department of Neurosurgery, University Hospital Schleswig-Holstein (UKSH), Lübeck. For ethical reasons — chiefly to avoid any influence on the surgical procedure — only residual tissue that would otherwise have been discarded was used for the study; no additional tissue was resected for research purposes. Written informed consent was obtained prior to surgery. All study participants had previously provided consent under the UKSH Broad Consent. This consent permits the use of clinical data and biomaterials generated during routine medical care at UKSH for research purposes. The study was approved by the Ethics Committee of the University of Lübeck (date of approval: 10.05.2024, number: AZ 2024-247) and is registered under Trial ID: DRKS00034299 (date of registration: 21.05.2024). Specimens were imaged either intraoperatively as fresh (native) tissue in the operating room or subsequently in the laboratory after formalin fixation.

Image data were transferred to the Department of Neuropathology at University Medical Center Hamburg-Eppendorf (UKE), where two neuropathologists independently reviewed the images in a blinded manner and without prior dedicated training in MPM image interpretation. To approximate the clinical setting of intraoperative frozen-section diagnostics, only limited metadata were available during review (patient age, sex, lesion location, and the clinically suspected diagnosis if available). Reviewers were additionally blinded to the specimen handling pathway (intraoperative fresh tissue imaging vs. laboratory imaging after formalin fixation). Because only residual tissue was imaged, MPM-based diagnoses were in general compared against the reference standard diagnosis obtained from routine neuropathological diagnostics — that is, the formalin-fixed paraffin-embedded (FFPE) histopathology of a separate tissue sample from the same lesion rather than of the identical imaged specimen. Only in equivocal cases was the post-MPM tissue itself processed for FFPE histology and used as reference.

### 4.2 Principles of multiphoton microscopy

Multiphoton microscopy (MPM) enables virtual optical sectioning without physical tissue cutting. Fluorescence is induced not by a single photon but by the near-simultaneous absorption of two or more lower-energy near-infrared photons whose combined energy induces an electronic transition; because these photons must coincide in space and time, excitation is confined predominantly to the focal volume of the objective, minimizing out-of-focus signal (Figure 8). The focal spot is raster-scanned through the specimen to reconstruct images in a pixel-wise fashion. This requires pulsed lasers with high peak powers in the kilowatt range and pulse durations of several hundred femtoseconds; because the average power delivered to the sample nonetheless remains low, usually well below one watt, the method is non-destructive and leaves the tissue suitable for subsequent specialized analyses.

**Figure 8:**
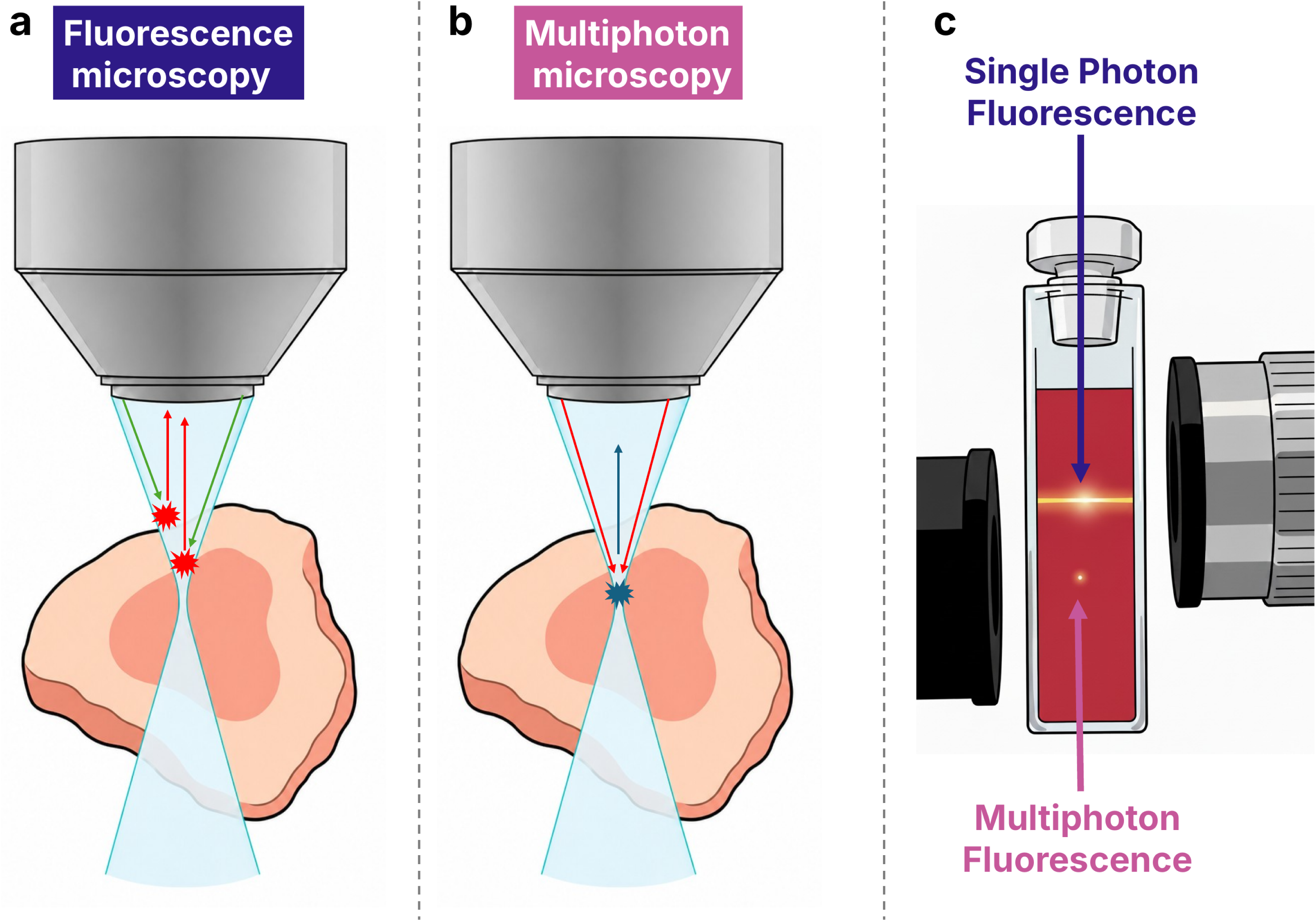
(a) In conventional fluorescence microscopy, single photons of relatively high energy (short wavelength) are used; each photon individually provides approximately the excitation energy required to raise the fluorophore in the tissue to its excited state, so excitation occurs throughout the illuminated volume. (b) In MPM, lower-energy (longer wavelength) photons are used; only when two (or more) photons arrive almost simultaneously at the same molecule does their combined energy match the excitation energy of the fluorophore, so excitation – and thus fluorescence – is confined to the focal point. (c) Comparison of conventional and multiphoton fluorescence emission in a cuvette, illustrating the difference between widespread excitation and excitation restricted to the focus.

In the system used in this study (pre-series device of the Histolution Tissue Scanner, Histolution GmbH, Lübeck, Germany; the system has since been CE-marked as an in vitro diagnostic medical device), the laser focus is scanned across the field of view of a high-magnification objective. After acquisition of each tile, a motorized stage translates the specimen to adjacent positions to generate a high-resolution mosaic covering the tissue area of interest.

### 4.3 Imaging process

Immediately after resection, specimens were stained with DAPI (nuclear stain) for 2 minutes according to the manufacturer’s staining protocol (Histolution GmbH), briefly rinsed in tap water, counterstained with eosin for 30 seconds, and rinsed again. For imaging, tissue was mounted in a sample holder consisting of a glass slide and a mechanism that gently presses the specimen against the slide surface.

An overview image was acquired first to define the region of interest. Imaging depth was then selected and MPM acquisition initiated. With the pre-series device, acquisition required approximately 2 min plus 4 min per cm² of tissue area. As the neurosurgical specimens were small, image acquisition and reconstruction required approximately 2–6 minutes, after which images were available for neuropathological review. For the 96 specimens with documented scan times, the median scan time was 2.6 min (interquartile range 1.9–3.3 min; range 1.0–9.5 min). In the current version of the system, the area-dependent acquisition time has since been substantially reduced.

### 4.4 Image processing

Fluorescence signals from DAPI and eosin were acquired using two spectrally separated detectors corresponding to the two emission channels. The two channels were converted into an H&E-like rendering using a virtual transillumination algorithm (Giacomelli et al., 2016) to approximate conventional bright-field histology. Individual image tiles were stitched into a composite mosaic using either the ImageJ plugin MIST (Chalfoun et al., 2017), executed automatically via script, or, in some cases, Microsoft Image Composite Editor. From the seventh batch onward, a flat-field correction and an improved stitching procedure were applied. In the current system, both are performed automatically by the device software.

### 4.5 Histology of FFPE-material

Formalin (4%) fixed and paraffin-embedded tissue sections (2 µm) were used for hematoxylin & eosin (H&E) staining following standard laboratory protocols. Digitalization was performed with the Hamamatsu NanoZoomer S20MD Slide scanner sytem (Hamamatsu Photonics K.K, Japan) and NDP.view (version 2.9.29) and further image processing with Fiji (Schindelin et al., 2012).

### 4.6 Statistical analysis

Diagnostic performance was calculated for each neuropathologist and summarized across both readers, with 95% confidence intervals according to Wilson. Differences between the two readers were assessed with Fisher’s exact test performed using the GraphPad QuickCalcs Fisher’s exact test calculator (GraphPad Software, accessed November 11, 2026). Interobserver agreement was quantified as raw percentage agreement, Cohen’s kappa (GraphPad Software, accessed November 11, 2026), Gwet’s AC1 and the prevalence- and bias-adjusted kappa (PABAK; for more than two categories equivalent to the Brennan–Prediger coefficient). Percentage agreement, Gwet’s AC1 and PABAK were calculated in Python (version 3.13) using the irrCAC package (version 0.4.4), which implements the agreement coefficients described by Gwet (2008); Wilson confidence intervals were also calculated in Python.

## 5 Data availability

Data can be provided upon reasonable request.

## 6 Code availability

Not applicable.

## 7 Acknowledgements – Funding

NH, LS, JLS, JK, JM, MB disclose no relevant funding. JEN was supported by the DFG (Emmy Noether program). This work was supported by the German Federal Ministry for Economic Affairs and Climate Action (BMWK) within the EXIST-Forschungstransfer programme on the basis of a decision by the German Bundestag (grant no. 03EUQSH045), and by the Schleswig-Holstein State Programme for Economic Affairs 2021–2027, co-funded by the European Union (ERDF) and by state funds of Schleswig-Holstein (project no. LPW21-E/1.3.3.4/558).

## 8 Author contributions

NH, LS: Formal analysis, Investigation, Validation, Methodology, Software, Visualization, Writing – original draft, Writing –review and editing JLS, JK, JM, JPK, MS, NK, AVP: Investigation, Validation, Writing – review and editing, Methodology, Software, Visualization MB, JN: Conceptualization, Formal analysis, Investigation, Validation, Writing – original draft, Writing – review and editing, Project administration, Methodology, Resources, Supervision

