## Supplemental Table 1 for "Digital Histology using Multiphoton Microscopy for rapid intraoperative diagnostics in neuro-oncology"

**Supplementary Table 1:**

Overview of underlying case series. Decision level 1 indicates whether the respective neuropathologist (NP) did (✓) or did not (x) recognize the tumor at hand. Decision level one discriminates the neuropathologists’ findings on the entity level: 0 = no tumor material at hand; 1 = suspected entity concordant with final diagnosis; 2 = no further classification was made; 3 = suspected entity not concordant with final diagnosis.

| Case number | Age at diagnosis | Sex | Localization | Final diagnosis | Decision Level 1 | | Decision Level 2 | |
|---|---|---|---|---|---|---|---|---|
| | | | | | **NP1** | **NP2** | **NP1** | **NP2** |
| 1A | 65 | m | partieto-occipital, right | Non-small cell carcinoma (in a patient with known bronchogenic carcinoma | ✓ | ✓ | 1 | 1 |
| 1B | 64 | f | frontal, right | Glioblastoma, IDH-wildtype, CNS WHO grade 4, MGMT promoter unmethylated | ✓ | ✓ | 1 | 1 |
| 1C | 29 | m | frontal, right | Atypical meningioma, CNS WHO grade 2 | ✓ | ✓ | 1 | 1 |
| 1D | 77 | f | frontal, right | Fibroblastic meningioma, CNS WHO grade 1 | ✓ | ✓ | 1 | 1 |
| 2A | 76 | m | frontal, right | Meningothelial meningioma, CNS WHO grade 1 | ✓ | ✓ | 1 | 1 |
| 2B | 58 | f | parietal, right | Glioblastoma, IDH wildtype, CNS WHO grade 4 | ✓ | ✓ | 1 | 1 |
| 2C | 72 | f | frontal, left | Transitional meningioma, CNS WHO grade 1 | ✓ | ✓ | 1 | 1 |
| 2D | 59 | m | parietal, right | Manifestation of bronchogenic adenocarcinoma | ✓ | ✓ | 0 | 0 |
| 2E | 70 | f | frontal, right | Meningothelial meningioma, CNS WHO grade 1 | ✓ | ✓ | 1 | 1 |
| 2F | 72 | f | frontal, right | Meningothelial meningioma, CNS WHO grade 1 | ✓ | ✓ | 1 | 2 |
| 2G | 49 | f | frontal, right | Astrocytoma, IDH1-mutant, with ATRX loss | ✓ | ✓ | 1 | 1 |
| 3A | 44 | f | thoracic T4/T5 | Meningothelial meningioma, CNS WHO grade 1 | ✓ | ✓ | 1 | 1 |
| 3B | 75 | m | frontal, left | Diffuse IDH-R132H-mutant, higher-grade glioma, NOS | x | ✓ | - | 1 |
| 3C | 26 | f | temporal, right | Pilocytic astrocytoma, CNS WHO grade 1, MGMT promoter unmethylated | ✓ | ✓ | 1 | 1 |
| 3D | 66 | m | cerebellum, right | Adenocarcinoma metastasis (Non-small cell lung cancer) | ✓ | ✓ | 1 | 2 |
| 3E | 71 | m | frontal, left | Higher-grade meningioma, histopathologically CNS WHO grade 2, TERT promoter wildtype | ✓ | ✓ | 2 | 1 |
| 3F | 57 | f | central cerebellum | Breast cancer metastasis | ✓ | ✓ | 0 | 0 |
| 3G | 74 | m | bilateral occipital | Meningioma, CNS WHO grade 2 | ✓ | ✓ | 1 | 1 |
| 3H | 76 | m | Pituitary gland | Papillary craniopharyngioma, CNS WHO grade 1 | ✓ | ✓ | 2 | 2 |
| 4A | 78 | m | central, left | Glioblastoma, IDH-wildtype, CNS WHO grade 4, MGMT promoter methylated | ✓ | ✓ | 2 | 1 |

| | | | | | | | | |
|---|---|---|---|---|---|---|---|---|
| 4B | 64 | f | parietal, right | Malignant solid tumor; poorly differentiated non-small cell carcinoma, not further classifiable | ✓ | ✓ | 2 | 2 |
| 4C | 31 | m | Pituitary gland | Gonadotroph pituitary neuroendocrine tumor (PitNET)/adenoma (PitNET)/Adenom | ✓ | ✓ | 1 | 1 |
| 4E | 67 | f | temporal, left | Glioblastoma, mesenchymal epigenetic subtype, MGMT promoter methylated | ✓ | ✓ | 1 | 1 |
| 4F | 55 | f | frontobasal | Large cell neuroendocrine carcinoma | ✓ | ✓ | 1 | 2 |
| 4G | 56 | f | thoracic | Transitional meningioma with increased proliferative activity, CNS WHO grade 1 | ✓ | ✓ | 1 | 1 |
| 4H | 80 | f | temporal, right | Neuroendocrine carcinoma consistent with small cell carcinoma | ✓ | ✓ | 2 | 2 |
| 4I | 67 | f | temporal, right | Glioblastoma | ✓ | ✓ | 2 | 1 |
| 4J | 71 | f | thoracic T10/T11 | Meningothelial meningioma, CNS WHO grade 1 | ✓ | ✓ | 1 | 1 |
| 4L | 54 | m | temporal, right | Meningothelial meningioma, CNS WHO grade 1 | ✓ | ✓ | 1 | 1 |
| 4M | 67 | f | occipital, right | Non-small cell carcinoma (in a patient with known bronchogenic carcinoma), with focal small areas of actinic necrosis | ✓ | ✓ | 0 | 0 |
| 4N | 63 | f | frontal, left | Metastasis of bronchogenic adenocarcinoma | ✓ | ✓ | 1 | 2 |
| 5A | 61 | f | frontal, right | Meningothelial meningioma, CNS WHO grade 1 | ✓ | ✓ | 1 | 1 |
| 5B | 30 | m | temporal, right | Oligodendroglioma, IDH-mutant and 1p/19q-codeleted, CNS WHO grade 2 | ✓ | ✓ | 1 | 1 |
| 5C | 84 | m | temporomesial, left | Higher-grade glioma, IDH-wildtype, MGMT promoter methylated, NEC | ✓ | x | 1 | - |
| 5D | 57 | m | cerebellum, right | Rosette-forming glioneuronal tumor, CNS WHO grade 1 | ✓ | ✓ | 0 | 0 |
| 5F | 54 | f | Wing of the sphenoid bone, left | Meningothelial meningioma, CNS WHO grade 1 | ✓ | ✓ | 1 | 1 |
| 5G | 62 | f | parietal, right | Glioblastoma, IDH-wildtype | ✓ | ✓ | 2 | 1 |
| 5H | 47 | f | post-central, left | Atypical meningioma, CNS WHO grade 2 | ✓ | ✓ | 1 | 1 |
| 5I | 48 | f | frontal, left | Atypical meningioma, CNS WHO grade 2 | ✓ | ✓ | 1 | 1 |
| 5J | 75 | f | frontotemporal, left | Higher-grade primary brain tumor, NOS (compatible with glioblastoma, IDH-wildtype) | ✓ | ✓ | 1 | 1 |
| 6AA | 75 | m | occipital | Atypical meningioma, CNS WHO grade 2 | ✓ | ✓ | 1 | 1 |
| 6B | 63 | f | Falx ceribri, right | Transitional meningioma, CNS WHO grade 1 | ✓ | ✓ | 1 | 1 |
| 6C | 58 | m | intradural, extramedullary | Myxopapillary ependymoma, CNS WHO grade 2 | ✓ | ✓ | 1 | 3 |
| 6D | 62 | f | frontal, right | Bronchogenic adenocarcinoma | ✓ | ✓ | 1 | 1 |
| 6DD | 48 | m | Convexity, right | Atypical meningioma, CNS WHO grade 2 | ✓ | ✓ | 1 | 1 |
| 6E | 55 | m | frontal, right | Atypical meningioma, CNS WHO grade 2 | ✓ | ✓ | 1 | 1 |
| 6EE | 69 | f | Wing of the sphenoid bone | Transitional meningioma, CNS WHO grade 1 | ✓ | ✓ | 1 | 1 |

| | | | | | | | | |
|---|---|---|---|---|---|---|---|---|
| 6F | 56 | m | frontal, left | Poorly differentiated adenocarcinoma, consistent with an adenocarcinoma of the esophagogastric junction (AEG tumor) | ✓ | ✓ | 1 | 1 |
| 6FF | 68 | f | frontal, left | Meningothelial meningioma, CNS WHO grade 1 | ✓ | ✓ | 1 | 1 |
| 6G | 78 | m | intrameatal, left | Posterior fossa subependymoma (methylation class) | ✓ | ✓ | 2 | 2 |
| 6H | 67 | f | temporal, left | Secondary manifestation of known glioblastoma, IDH-wildtype; hemorrhagic tumor, MGMT promoter methylated | ✓ | ✓ | 1 | 1 |
| 6I | 70 | f | temporal, left | Glioblastoma, IDH-wildtype, CNS WHO grade 4, MGMT promoter unmethylated | ✓ | ✓ | 2 | 1 |
| 6J | 89 | m | parietal, right | Glioblastoma, IDH-wildtype, CNS WHO grade 4, MGMT promoter methylated | ✓ | ✓ | 1 | 1 |
| 6K | 50 | f | frontal, right | Astrocytoma, IDH-mutant, CNS WHO grade 2, MGMT promoter unmethylated | ✓ | ✓ | 1 | 2 |
| 6KK | 51 | f | frontotemporal, left | Meningothelial meningioma, CNS WHO grade 1 | ✓ | ✓ | 1 | 1 |
| 6L | 71 | m | temporo-occipital, left | Glioblastoma, IDH-wildtype, CNS WHO grade 4 | ✓ | ✓ | 1 | 1 |
| 6M | 54 | f | temporal, left | Heterogeneous meningioma, CNS WHO grade 1 | ✓ | ✓ | 1 | 1 |
| 6N | 65 | m | intraspinal lumbar spine | Myxopapillary ependymoma, CNS WHO grade 2 | ✓ | ✓ | 1 | 1 |
| 6O | 67 | f | parietal, left | Brain tissue infiltrated by GFAP-positive astrocytic cells, without evidence of a circumscribed tumor component; IDH-mutant; methylation class consistent with astrocytoma | ✓ | ✓ | 1 | 1 |
| 6P | 89 | f | parietal, right | Glioblastoma, IDH-wildtype, CNS WHO grade 4, MGMT promoter methylated | ✓ | ✓ | 1 | 1 |
| 6Q | 34 | m | cerebellum, right | Capillary hemangioblastoma, CNS WHO grade 1 | ✓ | ✓ | 2 | 2 |
| 6R | 64 | m | temporoparietal, right | Glioblastoma, IDH-wildtype, CNS WHO grade 4, MGMT promoter unmethylated | ✓ | ✓ | 1 | 1 |
| 6S | 83 | m | temporoparietal, right | Heterogeneous meningioma, CNS WHO grade 1 | ✓ | ✓ | 1 | 1 |
| 6T | 68 | f | infratentorial | Transitional meningioma, CNS WHO grade 1 | ✓ | ✓ | 1 | 1 |
| 6U | 62 | m | temporal, right | Astrocytoma, IDH1-mutant, CNS WHO grade 4, MGMT promoter methylated | ✓ | ✓ | 1 | 1 |
| 6V | 60 | m | paravertebral L5, left | Schwannoma with marked regressive changes | ✓ | ✓ | 1 | 1 |
| 6W | 68 | m | frontal, right | Poorly differentiated pulmonary adenocarcinoma; atypical SATB2 expression | ✓ | ✓ | 1 | 1 |
| 6X | 78 | f | occipital, left \| cerebellum, right | Bronchogenic adenocarcinoma, with artifactual changes | ✓ | ✓ | 1 | 2 |
| 6Y | 51 | m | frontal, right | Anaplastic astrocytoma, IDH-mutant, CNS WHO grade 3, MGMT promoter methylated | ✓ | ✓ | 1 | 1 |

| | | | | | | | | |
|---|---|---|---|---|---|---|---|---|
| 6Z | 62 | m | frontal, left | Heterogeneous meningioma with choroid features, CNS WHO grade 2 | ✓ | ✓ | 1 | 1 |
| 7AA | 65 | m | temporal, right | Glioblastoma, IDH-wildtype, CNS WHO grade 4, MGMT promoter methylated | ✓ | ✓ | 1 | 1 |
| 7B | | m | temporal, right | Malignant spindle cell tumor, not classifiable by epigenetic profiling, MGMT promoter unmethylated | ✓ | x | 3 | - |
| 7BB | 85 | f | Wing of the sphenoid bone, right | Transitional meningioma, CNS WHO grade 1 | ✓ | ✓ | 1 | 1 |
| 7C | 41 | f | frontotemporal, right | Histologically classified as diffuse glioma; molecular analysis consistent with oligodendroglioma, IDH-mutant and 1p/19q-codeleted, CNS WHO grade 3 | ✓ | ✓ | 2 | 1 |
| 7CC | 31 | f | frontal, right/medial | Infiltration by plexiform neurofibroma | ✓ | ✓ | 1 | 1 |
| 7D | 45 | f | Pituitary gland | Poorly granulated corticotroph pituitary neuroendocrine tumor (PitNET)/adenoma | ✓ | ✓ | 1 | 1 |
| 7DD | 73 | f | Cerebellopontine angle, right | Meningothelial meningioma, CNS WHO grade 1 | ✓ | ✓ | 1 | 2 |
| 7E | 62 | m | spinal | Further manifestation of previously diagnosed glioblastoma, IDH-wildtype, CNS WHO grade 4 | ✓ | ✓ | 1 | 1 |
| 7G | 67 | f | Planum sphenoidale, right | Meningothelial meningioma, CNS WHO grade 1 | ✓ | ✓ | 1 | 1 |
| 7H | 77 | f | frontal, left | Meningioma with focally increased proliferative activity, CNS WHO grade 1 | ✓ | ✓ | 1 | 1 |
| 7I | 69 | m | parietal, left | Glioblastoma, IDH-wildtype, MGMT promoter unmethylated | ✓ | ✓ | 1 | 1 |
| 7J | 65 | m | temporal, left | Glioblastoma, IDH-wildtype, MGMT promoter methylated | ✓ | ✓ | 1 | 1 |
| 7K | 82 | f | temporopolar, left | Glioblastoma, IDH-wildtype, MGMT promoter methylated | ✓ | ✓ | 1 | 1 |
| 7L | 67 | m | Pituitary gland | Gonadotroph pituitary neuroendocrine tumor (PitNET)/adenoma | ✓ | x | 1 | - |
| 7LL | 57 | f | Intraspinal lumbar spine, left | Angiolipoma | ✓ | ✓ | 1 | 1 |
| 7M | 71 | m | temporal, left | Glioblastoma, IDH-wildtype | ✓ | ✓ | 1 | 1 |
| 7N | 44 | f | frontal, left | Meningothelial meningioma, CNS WHO grade 1 | ✓ | ✓ | 1 | 1 |
| 7O | 73 | m | Wing of the sphenoid bone, right | Meningothelial meningioma, CNS WHO grade 1 | ✓ | ✓ | 1 | 1 |
| 7P | 52 | m | frontal, left | Meningioma, CNS WHO grade 2, with focal necrosis | ✓ | ✓ | 1 | 1 |
| 7Q | 71 | f | frontal, right | Fibroblastic meningioma, CNS WHO grade 1 | ✓ | ✓ | 1 | 1 |
| 7R | 77 | f | occipital, right | Meningioma, TERT promoter wildtype, without homozygous CDKN2A/B deletion, CNS WHO grade 2 | ✓ | ✓ | 1 | 1 |
| 7S | 67 | m | frontal, right | Metastasis of gastrointestinal adenocarcinoma | ✓ | ✓ | 1 | 1 |
| 7T | 64 | m | temporal, right | Meningothelial meningioma, CNS WHO grade 1 | ✓ | ✓ | 1 | 1 |
| 7U | 36 | m | frontal, right | Oligodendroglioma, IDH-mutant and 1p/19q-codeleted, CNS WHO grade 3 | ✓ | x | 1 | - |

| | | | | | | | | |
|---|---|---|---|---|---|---|---|---|
| 7V | 28 | m | central, left | Astrocytoma, IDH-mutant, CNS WHO grade 3, MGMT promoter unmethylated | ✓ | ✓ | 1 | 1 |
| 7W | 84 | f | Wing of the sphenoid bone, right | Meningothelial meningioma with psammomatous features, CNS WHO grade 1 | ✓ | ✓ | 1 | 1 |
| 7X | 72 | f | frontal, left | Diffuse large B-cell lymphoma (DLBCL), without evidence of a MYC rearrangement | ✓ | ✓ | 2 | 2 |
| 7XX | 49 | f | intraspinal cervical, right | Most consistent with metaplastic myxoid meningioma, CNS WHO grade 1 | ✓ | ✓ | 1 | 2 |
| 7Y | 63 | m | central, left | Glioblastoma, IDH-wildtype, CNS WHO grade 4, MGMT promoter methylated | ✓ | ✓ | 2 | 1 |
| 7Z | 68 | m | frontal, right | Pleomorphic epithelioid tumor, most consistent with carcinoma metastasis; final diagnosis: carcinoma metastasis | ✓ | ✓ | 1 | 2 |
